# Case-ascertained household study of SARS-CoV-2 transmission across the pre-vaccine to vaccine era in Southeast Michigan, 2020–2022

**DOI:** 10.64898/2026.12.16.26370708

**Authors:** Johnny A. Uelmen, Emma L. Svenson, Sarah Gibes, Joshua G. Petrie, Erin J. McSpadden, Emily E. Bendall, Arnold S. Monto, Adam S. Lauring, Emily T. Martin

## Abstract

Although challenging to conduct, case-ascertained household studies offer a consistent setting for comparative studies of transmission as the pandemic evolved from pre-vaccination circulation to infection in the context of high vaccination rates. MHome, a case-ascertained household study in Southeast Michigan, was established in 2020 to characterize household transmission across multiple SARS-CoV-2 variants and rising vaccination coverage. From November 18, 2020, to March 1, 2022, 149 symptomatic, PCR-positive index cases identified at the University of Michigan Health System and their 222 household contacts (371 participants from 149 households) were enrolled. Nasal specimens were self-collected from all household contacts on days 0, 5, and 10 regardless of symptoms, with daily symptom diaries for 14 days; variants were assigned by whole-genome sequencing. Of 222 household contacts, 117 became laboratory-confirmed secondary cases (secondary attack rate [SAR] = 52.7%; 95% CI 46.1– 59.3), with a mean serial interval of 4.3 days (3.1–5.4). Among secondary cases with a severity classification, 96.2% were symptomatic, and only 2 contacts (1.9%), neither vaccinated at the time of infection, were hospitalized. Contacts of fully vaccinated index cases had a lower SAR than contacts of unvaccinated index cases (40.6% vs 58.2%; adjusted odds ratio 0.40, 95% CI 0.19–0.83), although infections after full vaccination were common (48 index cases and 27 contacts). Severe illness was too infrequent to estimate an effect of vaccination on severity.

Children <12 years, who were ineligible for vaccination during the majority of the study period, and their parents (ages 30–50) had the highest attack rates. The Alpha variant produced the highest SAR (61.9%), while Delta and early Omicron infections, which occurred as vaccination coverage rose, showed lower attack rates, shorter serial intervals, and milder illness. These comparisons, made within a single study using consistent methods, inform vaccination strategy and pandemic preparedness for respiratory pathogens.

## 1. Introduction

COVID-19, caused by SARS-CoV-2, remains one of the most consequential public health challenges of the 21st century, with more than seven million deaths directly attributed to the disease as of June 2026 [1,2]. Although effective vaccines and advances in clinical management have substantially reduced its mortality, SARS-CoV-2 continues to circulate and evolve [3–13]. The burden of disease is high: many survivors experience long COVID, with symptoms such as fatigue and cognitive dysfunction persisting for months after the acute infection has resolved; an estimated 7% of U.S. adults have experienced long COVID, and global estimates suggest that up to 40% of individuals with a confirmed diagnosis report lingering symptoms [14,15]. The resulting disruptions to the global workforce contribute to losses estimated in the trillions of U.S. dollars annually [16]. Understanding how SARS-CoV-2 continues to spread, therefore, remains a public health priority.

Given the devastating impact of the pandemic, health officials worldwide rapidly deployed evidence-based interventions to contain its spread [17,18]. During the early phases, public health and government authorities relied on social distancing measures—including stay-at-home orders, travel bans, and school and business closures—alongside mask requirements to reduce transmission and community spread [19]. Although effective, these interventions were difficult to sustain over the long term because of substantial variability in adherence and enforcement across countries and communities, and because they carried negative consequences for economies and for personal health and wellbeing [20,21]. Over time, successive waves of infection and widespread vaccination—including booster doses and updated formulations [22]— produced high levels of population immunity [23]. Subsequent work indicates that oral antiviral therapy can shorten the duration of viral shedding and may further reduce transmission [24].

Together, these efforts had a demonstrable impact on reducing the burden of COVID-19 in later years.

Nevertheless, intra-household transmission of SARS-CoV-2 remains problematic and presents an opportunity for mitigation and reduction of disease burden. Households are now the setting for the greatest proportion of SARS-CoV-2 transmission, and recent case-ascertained studies from the Omicron era document frequent transmission despite rising population immunity [25–32]. Households favor transmission because of the close, sustained contact they entail, including bedroom sharing, prolonged exposure between infected and susceptible individuals, household crowding, and a younger age composition [30,33]. Social vulnerability and deprivation remain important drivers of household spread, underscoring that transmission is shaped by both social and biological factors [34,35]. Accumulating evidence indicates that prior vaccination and infection reduce, but do not eliminate, household transmission [36–38].

Numerous studies have highlighted the need to improve understanding of household SARS-CoV-2 transmission [39–46]; however, these efforts have largely been limited to retrospective analyses of surveillance and contact-tracing data, in which household contacts are tested when they seek care or are identified through tracing rather than through scheduled sampling of every household member [47,48]. While informative, such studies are constrained by small numbers of enrolled households, the exclusion of households in which no transmission occurred, biases in case ascertainment, delayed reporting of symptoms and onsets, and overall lower quality and reliability of the information [27,42,47]. Case-ascertained studies, in which households are enrolled based on a test-positive index case, provide more accurate and detailed accounts of transmission [49–51]. When supplemented with frequent specimen collection and laboratory testing of index cases and contacts, these prospective designs enable more detailed and robust investigation of local transmission dynamics, including subtype- and strain-level variation in viral shedding and transmission [47,51]. Critically, few studies have captured the transition from pre-vaccine to post-vaccine household transmission within a single study, and within-study comparisons across variants remain rare.

The MHome study was a case-ascertained study of household contacts of individuals with a clinically-identified SARS-CoV-2 infection. Contacts were enrolled from November 2020 through March 2022 for intensive sampling and regular surveys. This time span allows for the evaluation of pre-vaccine transmission, post-vaccine transmission, and spread of Alpha, Delta, and early Omicron variants within a single, uniform study protocol.

## 2. Materials and methods

This study followed the STROBE (Strengthening the Reporting of Observational Studies in Epidemiology) reporting guideline for observational studies. As an observational investigation in which the assignment of interventions was not at the investigators’ discretion, the study did not require trial registration.

### 2.1. Research ethics

Written informed consent (paper or electronic) was obtained from all adults (>18 years). Parents and legal guardians provided written informed consent on behalf of minor children, and verbal assent was obtained from minors when possible. All participants were compensated for their time and effort. All personally identifiable information was removed prior to analysis, and reported data were grouped by age and household size. The study was reviewed and approved by the University of Michigan Institutional Review Board (HUM180896) and conducted in accordance with the Declaration of Helsinki.

### 2.2. Study design and participants

Potential index cases were identified through a positive clinical SARS-CoV-2 PCR test obtained at a University of Michigan Health System hospital or walk-in clinic. Through review of medical records or participant screening, potential index cases were deemed eligible if they met the following case definition: at least two of measured or self-reported fever, chills, rigors, myalgia, headache, sore throat, or new loss of taste or smell; or at least one of cough, shortness of breath, or difficulty breathing. Additional eligibility criteria included enrollment within 7 days of symptom onset or a positive test result, and residence in a household with at least one additional member willing to participate.

Eligible index cases and their household contacts were identified from medical records and invited to enroll. Initial contact was made by telephone to describe the study; upon assenting, demographic information and medical histories were collected. Enrollment officially began when the day-0 swab self-collection kit, informed consent documents, symptom diaries, enrollment surveys, and instructions were delivered to the household, typically through same- or next-day drop-off.

Nasal swabs were self-collected from all enrolled index cases and household contacts on days 0 (enrollment), 5, and 10, regardless of symptom status; parents collected specimens from their children, following the home self-collection protocol previously validated by this group [52]. Specimens were returned in universal transport medium within 2 days of sample collection, stored at 2–10°C, and processed at the end of each day. Daily symptom diaries were recorded for 14 days beginning on day 0 (enrollment). In cases of subsequent onset of new or worsening symptoms in the index case or onset of symptoms in a household contact, an additional swab was collected. After the initial 14 days, households were contacted weekly for four weeks to report respiratory illnesses; if a new illness met the case definition, a single swab was collected.

Individuals testing positive also completed a follow-up survey 7–14 days after illness onset to obtain information on recovery and infection-control behaviors.

### 2.3. Data sources

Contact information for enrolling index cases and households was obtained from medical records provided by the University of Michigan Health System. At enrollment, the following information was collected from each household member: date of birth, sociodemographic status, illness characteristics, sex, race and ethnicity, residential ZIP code, height and weight, self-rated general health prior to illness onset, vaccination status (influenza and COVID-19), smoking history, household characteristics, and educational attainment. Vaccination information was validated using health-system electronic medical records and the Michigan Care Improvement Registry (MCIR). The study was based at the University of Michigan, a large academic medical center in Ann Arbor whose hospitals and outpatient clinics serve a broad patient population spanning the surrounding region and the state of Michigan. Comorbidities and other health history were self-reported by participants at enrollment.

### 2.4. Laboratory analysis

Research specimens were tested for SARS-CoV-2 by RT-PCR (TaqPath COVID-19 Combo Kit, ThermoFisher Scientific) as previously described [53]; a specimen was considered positive when two or more of the three targets (N gene, ORF1ab, and S gene) were detected at Ct ≤ 37.

Available specimens from clinical testing of index cases were retrieved from the Michigan Medicine Clinical Microbiology Laboratory for sequencing, and all home-collected specimens with a cycle threshold <30 on any SARS-CoV-2 target were processed for sequencing. Whole-genome sequencing was performed on the Illumina or Oxford Nanopore Technologies platform using the ARTIC protocol and primer sets (v3, v4, and v4.1), as previously described [54,55]. Lineages were assigned using PANGO [56].

### 2.5. Outcomes and definitions

The primary outcomes were the household SAR, the SI, and the proportion of infections among exposed household contacts that were asymptomatic. Additional outcomes included illness characteristics with respect to vaccination status, illness severity, recovery, sociodemographic and economic status, age, sex, comorbidities, body mass index (BMI), and participant behavior. An index case was the household member with the earliest symptom onset date linked to a laboratory-confirmed nasal swab; each household had a single index case. When two or more laboratory-confirmed members shared the earliest onset date, the index case was assigned based on the greatest symptom severity from the daily diaries. Index cases were symptomatic by eligibility; because they were selected on the basis of symptoms, all comparisons of asymptomatic versus symptomatic infection were restricted to secondary cases. A household contact was any non-index member residing in the household; a contact with a laboratory-confirmed positive nasal swab during follow-up was classified as a secondary case.

Households whose index cases met eligibility criteria based on clinical testing but did not have a positive research specimen were excluded (n = 11 households, 25 members), as were six households with single-member participation, eight households lost to follow-up (24 members), and 15 households (43 members) that did not meet minimum data requirements (Fig. 1).

**Figure 1.**
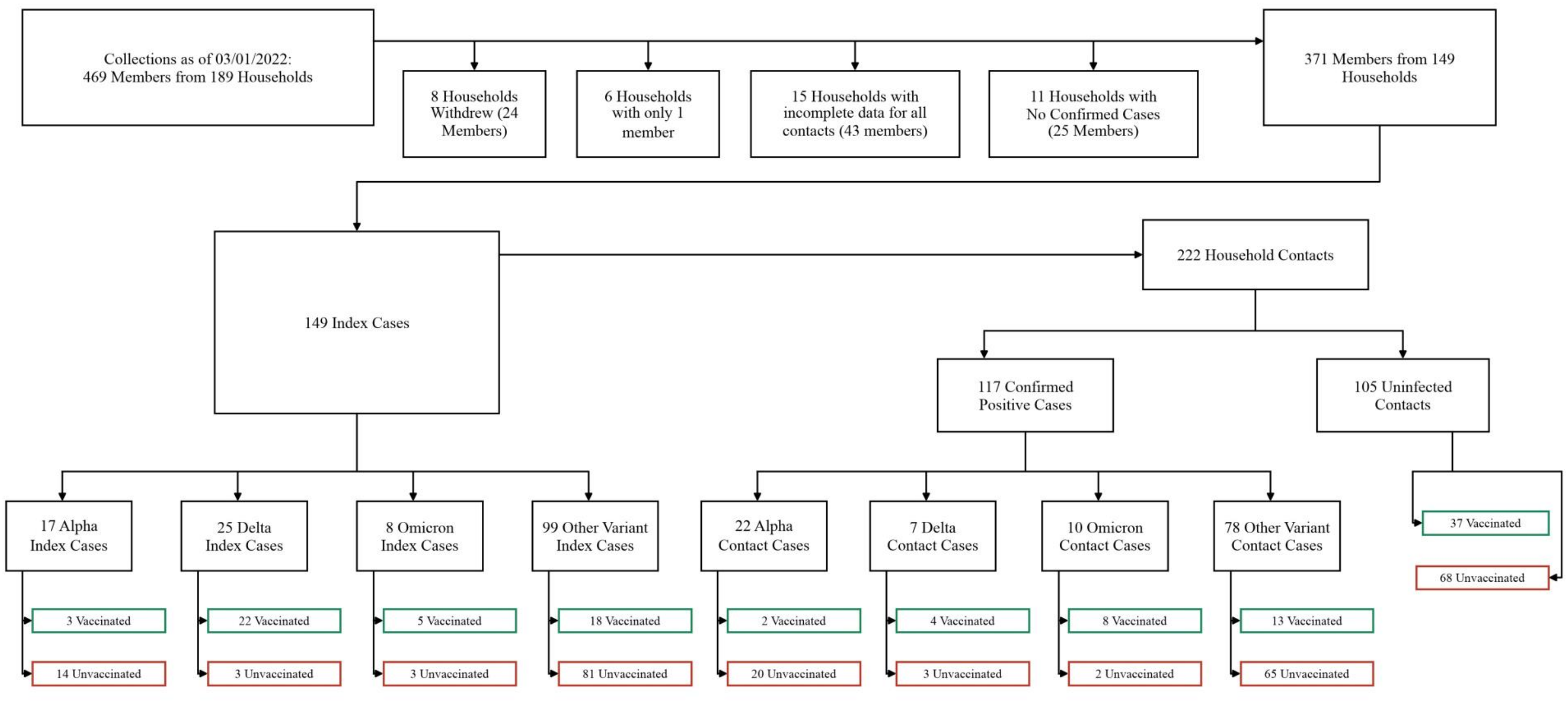
Diagram of participants enrolled in the study, arranged by case type (index vs. contact), laboratory-confirmed variant, and vaccination status at time of infection. Vaccinated: fully vaccinated (at least 14 days after the final primary-series dose) at illness onset for index and secondary cases, and at the household index case’s illness onset for uninfected contacts.

Contacts with onset dates more than 14 days from the most recent household illness onset (n = 2) were excluded. Illness severity was classified from the self-reported daily symptom diaries: cases reporting fever, shortness of breath, or difficulty breathing were classified as moderate; hospitalized cases as severe; and cases with any other symptoms as mild. Severity was classified for 243 of the 266 cases (139 index cases and 104 secondary cases). Vaccination status was categorized as: not vaccinated; partially vaccinated (one dose of a two-dose mRNA regimen); fully vaccinated (one dose of Ad26.COV2.S or two doses of mRNA-1273 or BNT162b2); or fully vaccinated plus booster. Infections in vaccinated individuals were defined as laboratory-confirmed infections with onset more than 14 days after full vaccination. Vaccination status was assigned from recorded dose dates: participants were considered fully vaccinated once at least 14 days had elapsed since the final dose of the primary series, assessed at illness onset for index cases and at the illness onset of the household index case for household contacts.

### 2.6. Statistical analysis

All outcomes (SAR, SI, and proportion asymptomatic) are expressed as means with 95% confidence intervals based on the t distribution. Within-group means were compared using analysis of variance with least-squares means, and comparisons across group types were assessed using generalized linear models. Attack rates and serial intervals were also evaluated as group means across three temporal periods defined by natural breaks between peak case counts among laboratory-confirmed COVID-19 cases in Michigan: period 1 (November 18, 2020–February 20, 2021), period 2 (February 21–July 4, 2021), and period 3 (July 5, 2021–March 1, 2022).

Associations between demographic, household, and vaccination characteristics and secondary infection among household contacts were estimated with multivariable logistic regression among contacts with complete covariate data (n = 204) and are reported as odds ratios (ORs) with 95% confidence intervals; effect tests are likelihood-ratio tests. Attack rates were compared between index–contact vaccination groups with the chi-square test, and the trend across the number of the pair who were vaccinated (neither, one, or both) was assessed with the Cochran–Armitage test. In a sensitivity analysis, study period was added to the logistic model. Exploratory models of asymptomatic versus symptomatic infection and of illness severity were not retained because of the small numbers of asymptomatic and severe secondary cases; these outcomes are reported descriptively. Analyses were conducted in SAS and JMP Pro 16.0.8 (SAS Institute, Cary, NC) and R (R Foundation for Statistical Computing); the final logistic model was fit in Python 3.14 (statsmodels 0.15).

## 3. Results

### 3.1. Study population

From November 18, 2020, to March 1, 2022, 469 participants from 189 households were enrolled. Of these, 98 participants (40 households) were excluded for loss to follow-up, single-member participation, or incomplete data, yielding a final population of 371 participants (149 index cases and 222 contacts) from 149 households (Fig. 1). The median age of household contacts (33.5 years; IQR 15–48) was comparable to that of index cases (37 years; IQR 25–51) (Table 1). Minors (<18 years) comprised 26 (17.4%) index cases and 62 (27.9%) contacts.

**Table 1.**
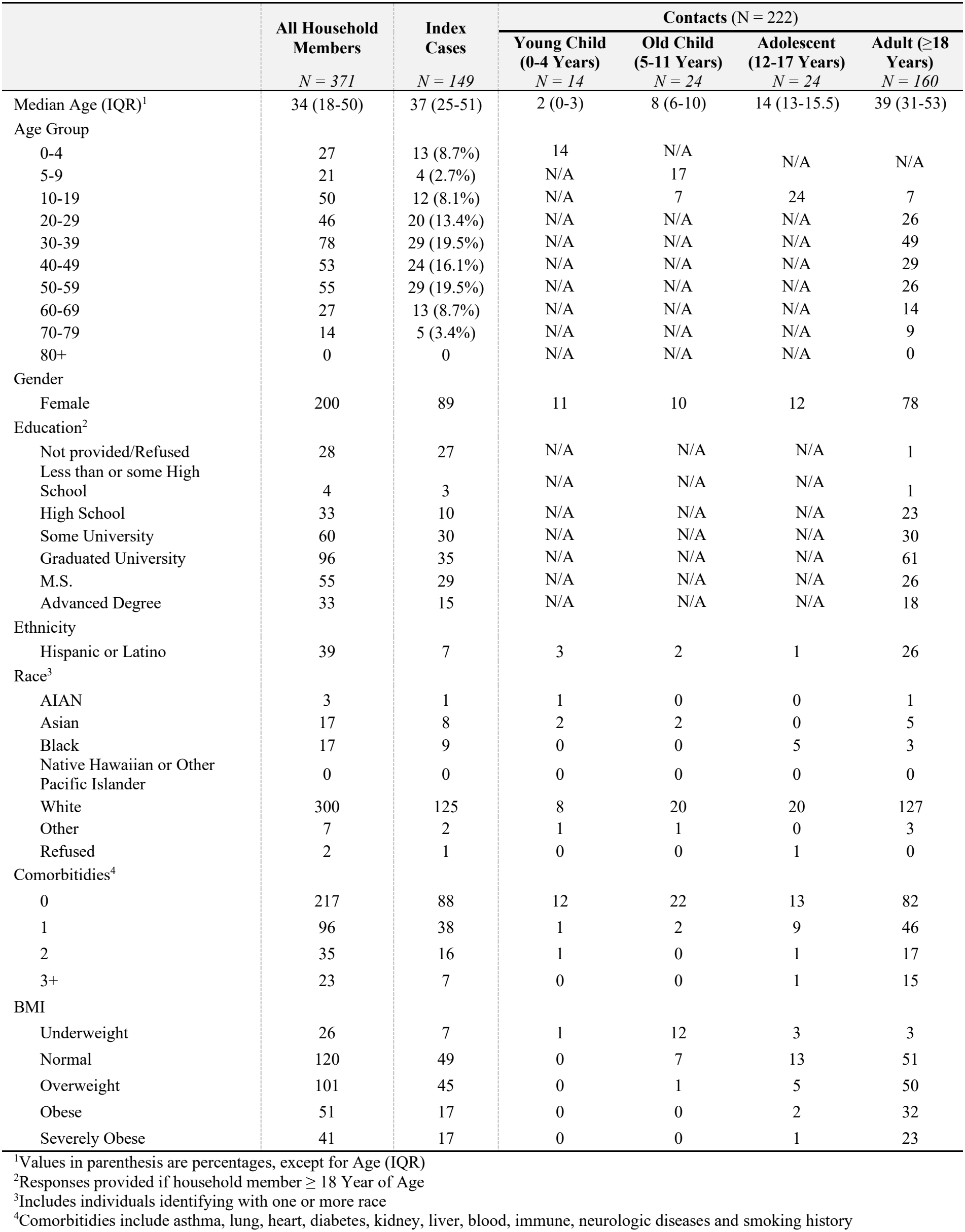
Summary of study population sociodemographic and health characteristics for all household members, index cases, and contacts by age group.

Participants were more frequently women (n = 200, 53.9%) as were index cases (n = 89, 59.7%). Adult participants were highly educated: 109 (88.6%) index cases and 135 (84.4%) contacts had received at least some university education. The population was 80.9% White, 4.6% Asian, 4.6% Black or African American, 0.8% American Indian or Alaska Native, and 1.9% other race. Most participants reported no comorbidities (index cases, 59.1%; contacts, 58.1%), and the two groups had similar BMI distributions.

### 3.2. Variants, severity, and infections after vaccination

Index cases by variant comprised 17 Alpha, 25 Delta, 8 Omicron, and 99 other or unsequenced lineages; of these, 3, 22, 5, and 18, respectively, were infections after full vaccination. Of 222 contacts, 105 (47.3%) remained uninfected. The 117 secondary cases comprised 22 Alpha, 7 Delta, 10 Omicron, and 78 other or unsequenced lineages, of which 2, 4, 8, and 13, respectively, were infections after full vaccination (Figs. 1 & 2; Table 2). Severity was classified for 243 of the 266 cases (139 index cases and 104 secondary cases). Index cases, who were symptomatic by eligibility, were predominantly mild (107, 77.0%) or moderate (27, 19.4%), and none was hospitalized; five index cases (3.6%) recorded no symptoms during diary follow-up. Among secondary cases, 4 (3.8%) were asymptomatic, 74 (71.2%) mild, and 24 (23.1%) moderate; two (1.9%) adult contacts, neither vaccinated at the time of infection, were hospitalized, and there were no deaths. In total, 75 infections after full vaccination were recorded (48 index cases [32.2%] and 27 contacts [12.2%]).

**Figure 2.**
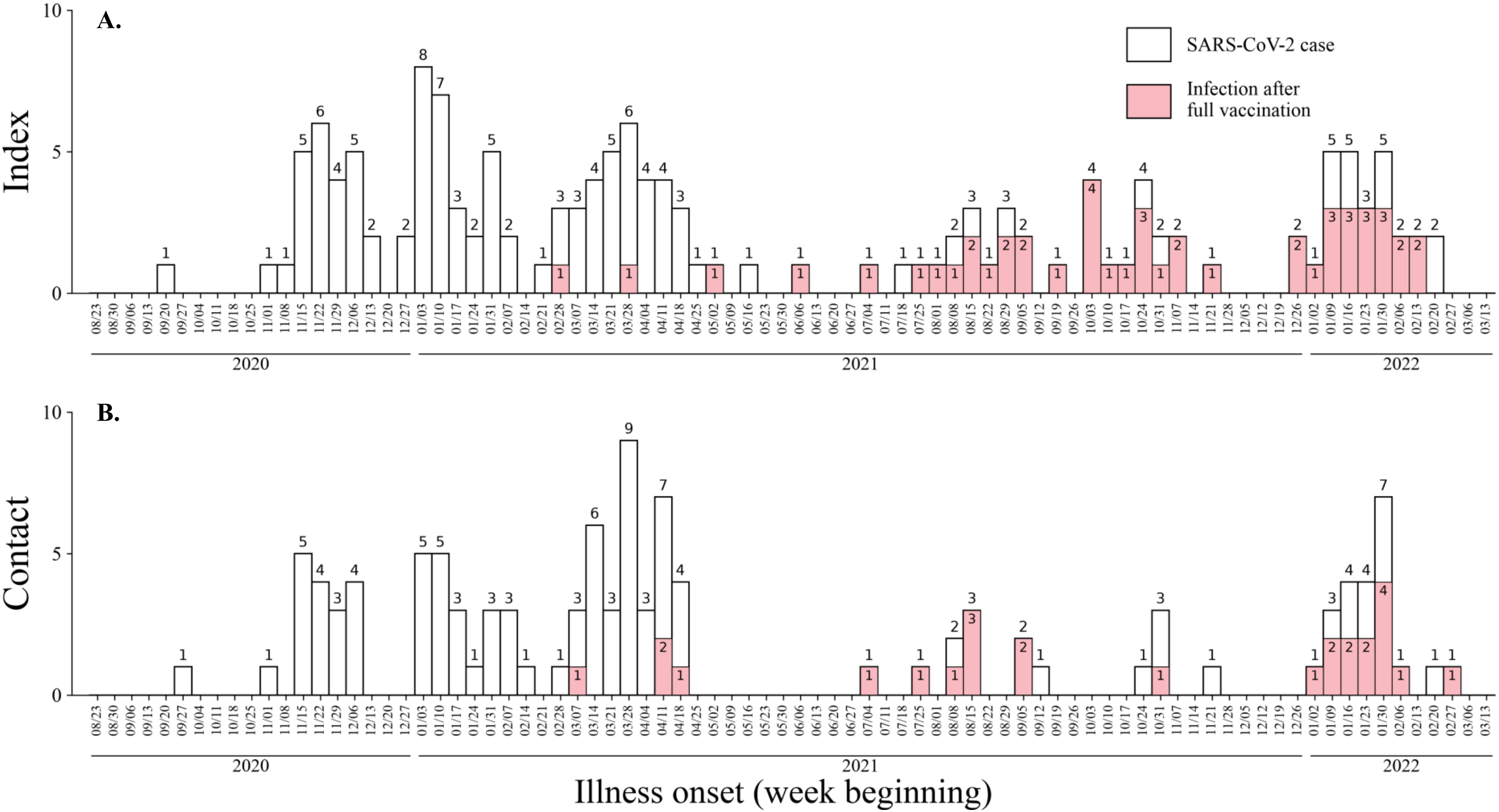
Epidemic curve of COVID-19 cases by index (A) and household contacts (B). Red values indicate infections after full vaccination. Five secondary cases without a recorded onset date are not shown.

**Table 2.** Laboratory-confirmed SARS-CoV-2 infections within the study population displayed by variant, infection severity, and infection after full vaccination for all household members, index cases, and contacts.

|  | **All Household Members** | **Index Cases** | **Contacts** (N = 222) |  |  |  |
|  |  |  | **Young Child (0-4 Years)** | **Old Child (5-11 Years)** | **Adolescent (12-17 Years)** | **Adult (≥18 Years)** |
|  | *N = 371* | *N = 149* | *N = 14* | *N = 24* | *N = 24* | *N = 160* |
|---|---|---|---|---|---|---|
| SARS-CoV-2 Lineage |  |  |  |  |  |  |
| B.1.1.7 (**A**) | 39 | 17 | 3 | 3 | 2 | 14 |
| B.1.617.2 (Δ) | 32 | 25 | 0 | 1 | 0 | 6 |
| B.1.1.529 (**O**) | 18 | 8 | 1 | 2 | 0 | 7 |
| Other Variant | 84 | 46 | 0 | 2 | 4 | 32 |
| B.1 | 6 | 4 | 0 | 0 | 0 | 2 |
| B.1.1 | 2 | 1 | 0 | 0 | 0 | 1 |
| B.1.1.1 | 1 | 0 | 0 | 0 | 0 | 1 |
| B.1.1.2 | 1 | 1 | 0 | 0 | 0 | 0 |
| B.1.1.4 | 1 | 0 | 0 | 0 | 0 | 1 |
| B.1.1.5 | 2 | 1 | 0 | 0 | 1 | 0 |
| B.1.2 | 40 | 26 | 0 | 1 | 1 | 12 |
| B.1.234 | 4 | 2 | 0 | 0 | 1 | 1 |
| B.1.240 | 4 | 2 | 0 | 0 | 0 | 2 |
| B.1.369 | 1 | 1 | 0 | 0 | 0 | 0 |
| B.1.427 | 6 | 3 | 0 | 0 | 0 | 3 |
| B.1.429 | 2 | 1 | 0 | 0 | 0 | 1 |
| B.1.526 | 2 | 0 | 0 | 0 | 0 | 2 |
| B.1.609 | 3 | 1 | 0 | 0 | 0 | 2 |
| C.37.1 | 3 | 1 | 0 | 0 | 0 | 2 |
| P.1 | 3 | 1 | 0 | 1 | 0 | 1 |
| P.2 | 3 | 1 | 0 | 0 | 1 | 1 |
| Unsequenced or low-quality sequence | 93 | 53 | 6 | 8 | 5 | 21 |
| Severity of Infection |  |  |  |  |  |  |
| Asymptomatic | 9 | 5 | 0 | 3 | 0 | 1 |
| Mild | 181 | 107 | 2 | 11 | 10 | 51 |
| Moderate | 51 | 27 | 1 | 1 | 1 | 21 |
| Severe (Hospital Admission) | 2 | 0 | 0 | 0 | 0 | 2 |
| Infection After Full Vaccination<sup>1</sup> | 75 | 48 | 0 | 3 | 1 | 23 |

<sup>1</sup>Pertains to individuals who were fully vaccinated prior to COVID-19 infection

### 3.3. Secondary attack rate and serial interval

The overall SAR was 52.7% (95% CI 46.1–59.3) and the mean SI was 4.3 days (3.1–5.4) (Table 3). Attack rates varied by age, sex, ethnicity, race, BMI, variant, and illness severity (Table 3). The SAR was higher when the index case was male (64.1%) than female (44.6%) and higher among female (61.3%) than male (44.1%) contacts; Hispanic or Latino contacts had a lower SAR (28.1%) than other contacts, and severely obese index cases transmitted most often (84.0%). Alpha index cases produced the highest SAR (61.9%), followed by other or unsequenced lineages (56.4%), Omicron (43.8%), and Delta (31.0%). Serial intervals varied less than attack rates across subgroups. Children under 12 years experienced the highest odds of infection and the highest attack rates: ages 0–4 (OR 2.4 [0.7–7.8]; SAR 71.4% [44.4–98.5]) and ages 5–11 (OR 1.92 [0.8–4.7]; SAR 66.7% [46.3–87.0]), compared with adolescents (ages 12–17; SAR 45.8%) and adults (SAR 50.0%) (Tables 3 and 4).

**Table 3.** Overall COVID-19 cases, attack rates, and serial intervals for the study population between November 18, 2020, and March 1, 2022, by sociodemographic, health, and infection characteristics. Asterisks placed after each value indicate within-group comparisons (least squares means). Asterisks above each group indicate a statistical difference in the entire-group comparison (GLM). Statistical significance indicated as *P* (*** = 0.001, ** = 0.01, * = 0.05).

|  | **Cases (#)** | **SARS-CoV-2 Cases/ Household Contacts** | **Secondary Infection Rate % (95% CI)** | **Serial Interval (Days, 95% CI)** |
|---|---|---|---|---|
| All Household Members | 149 | 117/222 | 52.7 (46.1-59.3) | 4.3 (3.1-5.4) |
| Household Size, number of people |  |  |  |  |
| 2 | 109 | 54/109 | 49.5 (40.0-59.1)*** | 4.5 (2.8-6.1)*** |
| 3 | 18 | 25/36 | 69.4 (53.6-85.3)*** | 3.3 (0.1-6.4)* |
| 4 | 13 | 21/39 | 53.8 (37.5-70.2)*** | 4.5 (2.7-6.3)* |
| ≥5 | 9 | 17/38 | 44.7 (28.2-61.3)*** | 2.3 (0-6.1) |
| Age of Index |  |  | * | * |
| 0-4 | 13 | 8/19 | 42.1 (17.7-66.6)** | 2.0 (0.8-3.2) |
| 5-9 | 4 | 10/14 | 71.4 (44.4-98.5)*** | 4.0 (0-29.4) |
| 10-19 | 12 | 15/28 | 53.6 (33.9-73.3)*** | 2.2 (0.6-3.7) |
| 20-29 | 20 | 10/24 | 41.7 (20.4-62.9)*** | 6.9 (0-14.0)*** |
| 30-39 | 29 | 25/42 | 59.5 (44.0-75.0)*** | 4.8 (2.4-7.2)** |
| 40-49 | 24 | 22/41 | 53.7 (37.7-69.6)*** | 4.8 (1.5-8.2)** |
| 50-59 | 29 | 16/35 | 45.7 (28.4-63.1)*** | 4.6 (0.8-8.3)** |
| 60-69 | 13 | 8/14 | 57.1 (27.5-86.8)*** | 2.7 (1.2-4.1) |
| 70-79 | 5 | 3/5 | 60.0 (0-100)* | 3.0 (N/A) |
| Age of Contact |  |  | * | * |
| 0-4 | 10 | 10/14 | 71.4 (44.4-98.5)*** | 5.8 (0-15.2)** |
| 5-9 | 11 | 11/17 | 64.7 (39.4-90.0)*** | 10 (N/A)** |
| 10-19 | 19 | 19/38 | 50.0 (33.3-66.7)*** | 5.0 (0-17.7) |
| 20-29 | 7 | 7/26 | 26.9 (8.7-45.2)** | 10.0 (0-24.4)*** |
| 30-39 | 26 | 26/49 | 53.1 (38.6-67.5)*** | 3.1 (2.0-4.2)** |
| 40-49 | 22 | 22/29 | 75.9 (59.3-92.4)*** | 3.0 (1.5-4.5)* |
| 50-59 | 12 | 12/26 | 46.2 (25.6-66.7)*** | 2.4 (1.4-3.5) |
| 60-69 | 7 | 7/14 | 50.0 (20.0-80.0)** | 5.6 (0-11.2)** |
| 70-79 | 3 | 3/9 | 33.3 (0-71.8)* | 3.0 (N/A) |
| Index Sex |  |  | ** |  |
| Female | 89 | 58/130 | 44.6 (36.0-53.3) | 4.8 (2.6-6.9) |
| Male | 60 | 59/92 | 64.1 (54.1-74.1) | 3.8 (2.5-5.0) |
| Contact Sex |  |  | * |  |
| Female | 68 | 68/111 | 61.3 (52.1-70.5) | 3.5 (2.5-4.6) |
| Male | 49 | 49/111 | 44.1 (34.8-53.5) | 5.3 (2.8-7.7) |
| Index Education |  |  |  | * |
| Less than or some High School | 3 | 2/5 | 40.0 (0-100) | 10.0 (N/A**) |
| High School | 10 | 10/11 | 90.9 (70.7-100)*** | 3.6 (0-7.2)* |
| Some University | 30 | 21/44 | 47.7 (32.4-63.1)*** | 3.1 (0.7-5.5)** |
| Graduated University | 35 | 20/44 | 45.5 (30.1-60.8)*** | 3.6 (2.3-5.0)** |
| M.S. | 29 | 17/35 | 48.6 (31.2-66.0)*** | 9.0 (2.3-15.7)*** |
| Advanced Degree | 15 | 17/26 | 65.4 (45.8-85.0)*** | 4.4 (0.4-8.4)** |
| Not provided/refused | 27 | 30/57 | 52.6 (39.3-66.0)*** | 2.6 (1.7-3.5)* |
| Contact Education |  |  |  |  |
| Less than or some High School | 0 | 0/1 | 0 (N/A) | N/A |
| High School | 11 | 11/23 | 47.8 (25.7-69.9)*** | 3.2 (1.4-5.0) |
| Some University | 15 | 15/30 | 50.0 (31.0-69.0)*** | 3.7 (0-8.1)* |
| Graduated University | 32 | 32/61 | 52.5 (39.6-65.4)*** | 5.3 (2.2-8.3)*** |
| M.S. | 11 | 11/26 | 42.3 (22.0-62.7)*** | 2.4 (1.1-3.6) |
| Advanced Degree | 11 | 11/18 | 61.1 (36.2-86.1)*** | 3.7 (1.0-6.3)* |
| Not provided/refused | 37 | 37/63 | 58.7 (46.2-71.2)*** | 6.1 (1.9-10.4)** |
| Index Ethnicity |  |  |  |  |
| Hispanic or Latino | 7 | 9/15 | 60.0 (31.9-88.1) | 3.5 (0-9.3) |
| Contact Ethnicity |  |  | *** | *** |
| Hispanic or Latino | 9 | 9/32 | 28.1 (11.7-44.6) | 4.25 (3.07-5.43) |
| Index Race |  |  | * |  |
| AIAN | 1 | 1/1 | 100 (N/A)* | 1.0 (N/A) |
| Asian | 8 | 5/10 | 50.0 (12.3-87.7)** | 1.8 (0.4-3.2) |
| Black | 9 | 11/12 | 91.7 (73.3-100)*** | 5.0 (2.1-7.9)* |
| Native Hawaiian or Other Pacific Islander | 0 | 0 | N/A | N/A |
| White | 125 | 90/181 | 49.7 (42.4-57.1)*** | 4.3 (3.0-5.7)*** |
| Other | 2 | 7/9 | 77.8 (43.9-100)*** | 1.0 (N/A) |
| Contact Race |  |  |  |  |
| AIAN | 2 | 2/2 | 100 (N/A)** | 3.0 (0-28.4) |
| Asian | 6 | 6/9 | 66.7 (28.2-100)*** | 2.0 (N/A) |
| Black | 5 | 5/8 | 62.5 (19.2-100)** | 6.5 (0.1-12.9)* |
| Native Hawaiian or Other Pacific Islander | 0 | 0 | N/A | N/A |
| White | 95 | 95/175 | 54.3 (46.8-61.8)*** | 4.1 (2.9-5.4)*** |
| Other | 3 | 3/5 | 60.0 (0-100)** | 9.0 (N/A)* |
| Index Comorbidities |  |  |  |  |
| 0 | 88 | 71/132 | 53.8 (45.2-62.5)*** | 4.3 (3.1-5.5)*** |
| 1 | 38 | 26/59 | 44.1 (31.0-57.1)*** | 2.8 (1.6-4.0)* |
| 2 | 16 | 13/22 | 59.1 (36.8-81.4)*** | 7.8 (0-23.9)** |
| 3+ | 7 | 7/9 | 77.8 (43.9-100)*** | 4.0 (NA) |
| Contact Comorbidities |  |  |  |  |
| 0 | 71 | 71/129 | 55.0 (46.3-63.7)*** | 3.3 (2.1-4.5)*** |
| 1 | 30 | 30/58 | 51.7 (38.5-65.0)*** | 6.6 (3.3-10.0)*** |
| 2 | 11 | 11/19 | 57.9 (33.4-82.3)*** | 2.8 (1.4-4.2) |
| 3+ | 5 | 5/16 | 31.3 (5.7-56.8)** | 3.7 (0-8.8) |
| Index BMI |  |  | ** |  |
| Underweight | 7 | 7/16 | 43.8 (16.4-71.1)** | 1.5 (0.6-2.4) |
| Normal | 49 | 34/68 | 50.0 (37.8-62.2)*** | 4.4 (1.0-7.7)** |
| Overweight | 45 | 22/58 | 37.9 (25.1-50.8)*** | 4.9 (2.5-7.3)** |
| Obese | 17 | 15/29 | 51.7 (32.4-71.1)*** | 3.8 (2.0-5.6) |
| Severely Obese | 17 | 21/25 | 84.0 (68.6-99.4)*** | 5.4 (2.3-8.6)** |
| Contact BMI |  |  |  |  |
| Underweight | 8 | 8/19 | 42.1 (17.7-66.6)** | 10.0 (N/A)* |
| Normal | 35 | 35/71 | 49.3 (37.4-61.2)*** | 4.8 (2.3-7.4)*** |
| Overweight | 29 | 29/56 | 51.8 (38.3-65.3)*** | 3.3 (1.3-5.3)** |
| Obese | 18 | 18/34 | 52.9 (35.3-70.6)*** | 2.9 (1.7-4.1)* |
| Severely Obese | 12 | 12/24 | 50.0 (28.4-71.6)*** | 4.8 (0-10.2)** |
| Index Laboratory Confirmed SARS-CoV-2 Infection |  |  |  |  |
| B.1.1.7 | 17 | 13/21 | 61.9 (39.3-84.6)*** | 4.0 (0-8.7) |
| B.1.617.2 | 25 | 9/29 | 31.0 (13.1-48.9)** | 3.4 (1.3-5.5) |
| B.1.1.529 | 8 | 7/16 | 43.8 (16.4-71.1)** | 2.7 (0-9.8) |
| Other Variant | 99 | 88/156 | 56.4 (48.5-64.3)*** | 4.5 (3.0-6.0)*** |
| Index Severity of Infection |  |  | * |  |
| Asymptomatic | 5 | 8/10 | 80.0 (49.8-100)*** | 8.0 (0-33.4)* |
| Mild | 107 | 89/161 | 55.3 (47.5-63.0)*** | 4.1 (2.6-5.6)*** |
| Moderate | 27 | 12/34 | 35.3 (18.4-52.2)*** | 3.8 (2.8-4.8)* |
| Severe (Hospital Admission) | 0 | 0 | N/A | N/A |
| Contact Severity of Infection |  |  | *** |  |
| Asymptomatic | 4 | 4/30 | 13.3 (0-26.2) | 10.0 (N/A)* |
| Mild | 74 | 74/117 | 63.2 (54.4-72.1)*** | 4.4 (2.8-6.0)*** |
| Moderate | 24 | 24/33 | 72.7 (56.7-88.8)*** | 2.7 (1.8-3.5)* |
| Severe (Hospital Admission) | 2 | 2/2 | 100 (N/A)** | 2.0 (0-14.7) |
| Index Infection After Full Vaccination | 48 | 28/69 | 40.6 (28.7-52.5)* | 4.4 (2.1-6.7) |
| Contact Infection After Full Vaccination | 27 | 8/17<sup>1</sup> | 47.1 (20.6-73.5) | 4.0 (0-9.0) |

<sup>1</sup>Cases (n=8) and exposed contacts (n=17) refers to remaining individuals in households where another household contact (excluding index) was infected after full vaccination

**Table 4.** Overall distribution of SARS-CoV-2 cases among household contacts, stratified by age group (young child, old child, adolescent, and adult).

|  | **Contacts** (N = 222) |  |  |  |
| **Outcome** | **Young Child (0-4 Years)** | **Old Child (5-11 Years)** | **Adolescent (12-17 Years)** | **Adult (≥18 Years)** |
|---|---|---|---|---|
| Case | 10 (71.4%) | 16 (66.7%) | 11 (45.8%) | 80 (50.0%) |
| Not Case | 4 (28.6%) | 8 (33.3%) | 13 (54.2%) | 80 (50.0%) |
| Odds Ratio | 2.4 (0.7-7.8) | 1.92 (0.8-4.7) | 0.73 (0.3-1.7) | 0.68 (0.4-1.2) |
| SAR | 71.4 (44.4-98.5) | 66.7 (46.3-87.0) | 45.8 (24.3-67.3) | 50.0 (42.2-57.8) |
| SI | 5.8 (0-15.2) | 10.0 (N/A) | 5.0 (0-17.7) | 3.9 (2.7-5.2) |

### 3.4. Vaccination and temporal trends

Household SAR was highest in period 2 (62.1%; 95% CI 49.2–74.9) and lowest in period 3 (44.7%; 33.9–55.5), and the mean SI shortened from 5.5 days in period 1 to 3.7 days in period 3 (Table 5). Full vaccination of the index case was associated with lower household transmission (SAR 40.6% among contacts of vaccinated vs 58.2% among contacts of unvaccinated index cases; Table 6A). When contacts were also classified by their own vaccination status at the onset of the index illness (Table 6B), the SAR was 39.1% when both index and contact were fully vaccinated, 43.5% when only the index was vaccinated, 50.0% when only the contact was vaccinated, and 59.3% when neither was vaccinated. The SAR was lower when both were vaccinated than when neither was (OR 0.44, 95% CI 0.22–0.88; P = 0.018) and declined with the number of the pair who were vaccinated (59.3% with neither, 46.3% with one, and 39.1% with both; P for trend = 0.012). The two groups in which only one of the pair was vaccinated were small (23 and 18 contacts), and the overall difference among the four groups was not statistically significant (P = 0.09). Index vaccination was concentrated in the last study period: 64 of the 69 contacts of vaccinated index cases were in period 3, and within that period the SAR was 43.8% (28 of 64) among contacts of vaccinated index cases and 47.6% (10 of 21) among contacts of unvaccinated index cases. Infections after full vaccination were common (75 of 266 laboratory-confirmed infections, 28.2%). Severe illness was rare: the only two hospitalizations occurred in secondary cases who were unvaccinated at the time of infection, and no index case was hospitalized. Because no severe events occurred among vaccinated participants, the association between vaccination and severity could not be estimated and is reported descriptively.

**Table 5.** Attack rate and serial interval among exposed household contacts by temporal interval, indicated as wave periods (period 1 = Nov. 18, 2020 – Feb. 20, 2021, period 2 = Feb. 21, 2021 – Jul. 4 2021, period 3 = Jul. 5, 2021 – Mar. 1, 2022) coinciding with natural breaks between peak cases among the all COVID-19 cases in Michigan.

| **Wave Period** | **Index Cases** | **Cases** | **Exposed Contacts** | **SAR (%)** | **SI (Days)** |
|---|---|---|---|---|---|
| 1 | 54 | 43 | 79 | 54.4*** | 5.5*** |
|  |  |  |  | (43.2-65.7) | (1.8-9.2) |
| 2 | 37 | 36 | 58 | 62.1*** | 3.9** |
|  |  |  |  | (49.2-74.9) | (2.7-5.2) |
| 3 | 58 | 38 | 85 | 44.7*** | 3.7** |
|  |  |  |  | (33.9-55.5) | (2.2-5.3) |

**Table 6.**
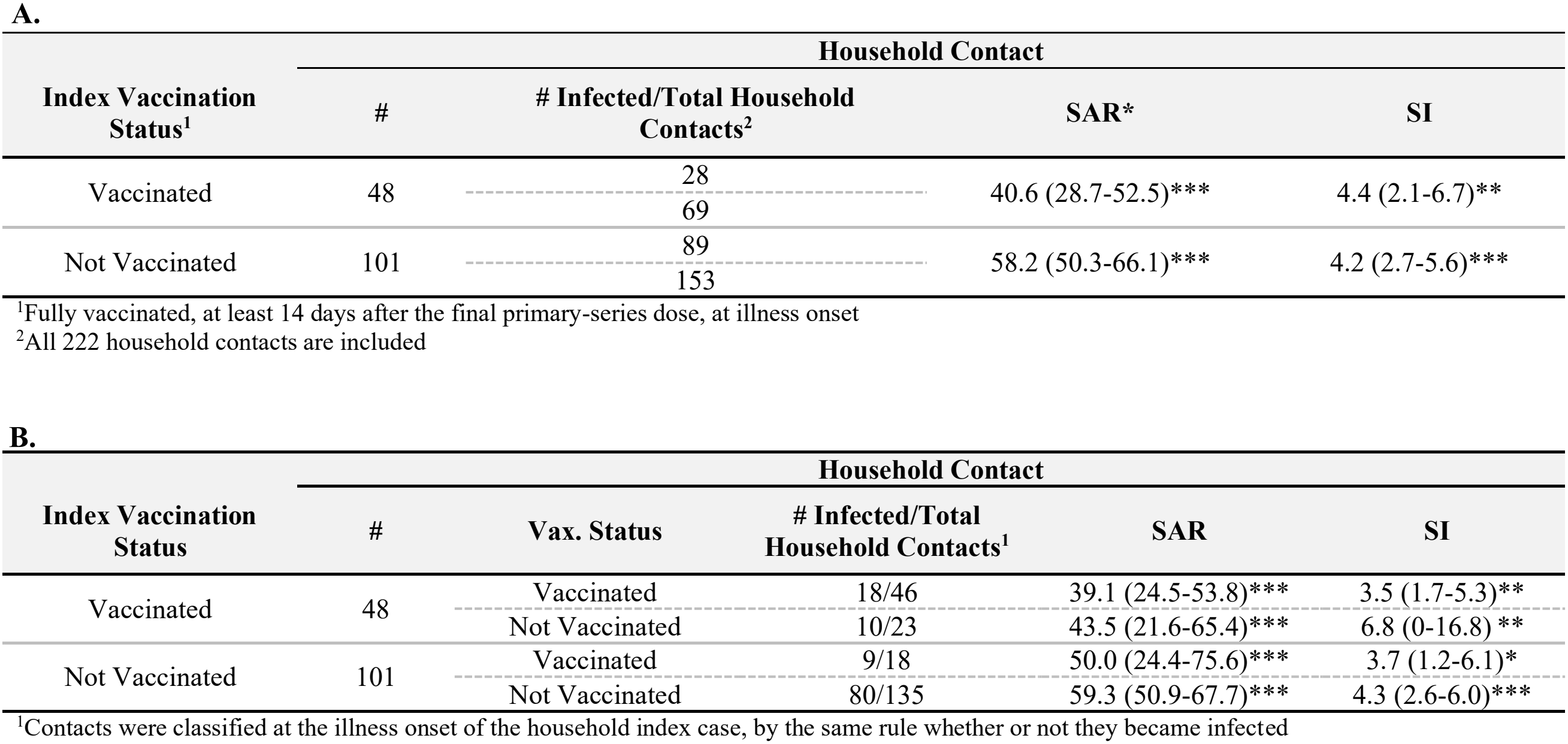
Household contact attack rate and serial interval values based on index vaccination status at illness onset (A) and within this assessment, the household transmission among the vaccination status of exposed contacts at index illness onset (B).

| **A.** |  |  |  |  |  |
|  | **Household Contact** |  |  |  |  |
| **Index Vaccination Status<sup>1</sup>** | **#** | **# Infected/Total Household Contacts<sup>2</sup>** |  | **SAR\*** | **SI** |
|---|---|---|---|---|---|
| Vaccinated | 48 | 28 |  | 40.6 (28.7-52.5)*** | 4.4 (2.1-6.7)** |
|  |  | 69 |  |  |  |
| Not Vaccinated | 101 | 89 |  | 58.2 (50.3-66.1)*** | 4.2 (2.7-5.6)*** |
|  |  | 153 |  |  |  |
| **B.** |  |  |  |  |  |
|  | **Household Contact** |  |  |  |  |
| **Index Vaccination Status** | **#** | **Vax. Status** | **# Infected/Total Household Contacts<sup>1</sup>** | **SAR** | **SI** |
| Vaccinated | 48 | Vaccinated | 18/46 | 39.1 (24.5-53.8)*** | 3.5 (1.7-5.3)** |
|  |  | Not Vaccinated | 10/23 | 43.5 (21.6-65.4)*** | 6.8 (0-16.8) ** |
| Not Vaccinated | 101 | Vaccinated | 9/18 | 50.0 (24.4-75.6)*** | 3.7 (1.2-6.1)* |
|  |  | Not Vaccinated | 80/135 | 59.3 (50.9-67.7)*** | 4.3 (2.6-6.0)*** |

<sup>1</sup>Fully vaccinated, at least 14 days after the final primary-series dose, at illness onset
<sup>2</sup>All 222 household contacts are included
<sup>1</sup>Contacts were classified at the illness onset of the household index case, by the same rule whether or not they became infected

### 3.5. Factors associated with secondary infection

In a multivariable logistic model of secondary infection among the 204 household contacts with complete covariate data (Table 7), the odds of infection were lower when the index case had been fully vaccinated before illness (OR 0.40, 95% CI 0.19–0.83) and among contacts of Hispanic or Latino ethnicity (OR 0.24, 95% CI 0.09–0.63), after adjustment for contact sex, contact comorbidities, index sex, household size, index age, index comorbidities, and contact BMI. When study period was added to this model as a sensitivity analysis, the estimate for index vaccination was similar in size but imprecise (OR 0.30, 95% CI 0.08–1.20). Male contacts (OR 0.56, 95% CI 0.28–1.13) and contacts with more comorbid conditions (OR 0.80 per additional condition, 95% CI 0.57–1.11) had lower odds of infection, although these estimates were imprecise. Exploratory models of asymptomatic versus symptomatic infection and of illness severity were not retained because of the small numbers of asymptomatic and severe secondary cases (Section 2.6).

**Table 7.** Multivariable logistic regression model of secondary infection (case vs. non-case) among the 204 exposed household contacts with complete covariate data. Odds ratios (OR) with 95% confidence intervals are relative to the reference level shown; effect tests are likelihood-ratio (LR) tests. Predictors are arranged by their contribution to the model.

| **Predictor** | **Level / unit** | **OR (95% CI)** | **LR χ<sup>2</sup>** | **df** | ***P*** |
|---|---|---|---|---|---|
| **Whole model<sup>1</sup> (n = 204; 102 secondary cases)** |  |  | **35.53** | **19** | **0.012** |
| Contact Hispanic or Latino ethnicity | No | 1 (ref.) | 9.39 | 1 | 0.002 |
|  | Yes | 0.24 (0.09–0.63) |  |  |  |
| Index infection after full vaccination | No | 1 (ref.) | 6.24 | 1 | 0.012 |
|  | Yes | 0.40 (0.19–0.83) |  |  |  |
| Contact sex | Female | 1 (ref.) | 2.65 | 1 | 0.104 |
|  | Male | 0.56 (0.28–1.13) |  |  |  |
| Index sex | Female | 1 (ref.) | 2.37 | 1 | 0.123 |
|  | Male | 1.72 (0.86–3.43) |  |  |  |
| Contact comorbidities | per additional condition | 0.80 (0.57–1.11) | 1.84 | 1 | 0.175 |
| Household size | per additional member | 0.88 (0.66–1.18) | 0.74 | 1 | 0.388 |
| Index comorbidities | per additional condition | 1.13 (0.84–1.52) | 0.73 | 1 | 0.393 |
| Index age, years | 30–39 | 1 (ref.) | 8.36 | 8 | 0.399 |
|  | 0–4 | 0.26 (0.07–0.99) |  |  |  |
|  | 5–9 | 1.57 (0.30–8.10) |  |  |  |
|  | 10–19 | 0.56 (0.17–1.83) |  |  |  |
|  | 20–29 | 0.30 (0.09–1.05) |  |  |  |
|  | 40–49 | 0.79 (0.27–2.30) |  |  |  |
|  | 50–59 | 0.43 (0.15–1.26) |  |  |  |
|  | 60–69 | 0.75 (0.18–3.13) |  |  |  |
|  | 70–79 | 0.47 (0.06–3.80) |  |  |  |
| Contact BMI category | Normal | 1 (ref.) | 1.91 | 4 | 0.752 |
|  | Underweight | 0.99 (0.30–3.26) |  |  |  |
|  | Overweight | 1.59 (0.72–3.53) |  |  |  |
|  | Obese | 1.65 (0.63–4.35) |  |  |  |
|  | Severely obese | 1.34 (0.47–3.81) |  |  |  |

<sup>1</sup>Generalized linear model with binomial distribution and logit link, fit by maximum likelihood (AICc = 291.86). Index vaccination status was assigned from vaccination dates for all households. Contacts with missing BMI category (n = 18) were excluded.

## 4. Discussion

In this case-ascertained household study spanning the pre-vaccine through early-Omicron periods, 149 SARS-CoV-2 index cases exposed 222 household contacts, of whom 117 became laboratory-confirmed cases (SAR 52.7%; 95% CI 46.1–59.3) with a mean serial interval of 4.3 days (Table 3; Fig. 1). This SAR sits at the upper range of published household estimates and is consistent with recent meta-analytic and prospective work. Whereas many early-pandemic cohorts reported attack rates below 40% [41,43,46], intensively sampled case-ascertained studies—including a Dutch BA.2 cohort (household SAR 51–60%) [12], a Shanghai Omicron cohort [57], and two large U.S. multisite studies in which roughly 60% of contacts became infected [37]—report substantially higher rates, reflecting the more complete ascertainment afforded by repeated specimen collection regardless of symptoms. Community-based cohorts in other international settings have reported comparably high household transmission [58].

A central finding is that full vaccination of the index case was associated with lower household transmission: the SAR was 40.6% among contacts of vaccinated index cases and 58.2% among contacts of unvaccinated index cases (Table 6A), and the association persisted after adjustment for household and individual characteristics (OR 0.40, 95% CI 0.19–0.83; Table 7). Vaccinated contacts of vaccinated index cases had about half the odds of infection of unvaccinated contacts of unvaccinated index cases (39.1% vs 59.3%; OR 0.44, 95% CI 0.22– 0.88; Table 6B). Infections after full vaccination were nonetheless common, occurring in 32.2% of index cases and 12.2% of contacts. Severe illness was rare—only two hospitalizations, both in contacts who were unvaccinated at the time of infection, and no deaths—even as the virus spread efficiently within households. Because no severe events occurred among vaccinated participants, the data are compatible with, but cannot quantify, a protective effect of vaccination against severe illness. This pattern aligns with accumulating evidence that prior vaccination and infection reduce, but do not eliminate, onward household transmission [36–38], and that the protective benefit is strongest when the last immunizing event is recent [37]. From a public health standpoint, these data reinforce vaccination as a tool for reducing household spread as well as for preventing severe outcomes, with the caveat that protection against infection is incomplete and wanes with time since the last immunizing event.

The age distribution of infections highlights the consequences of vaccine timing. Children under 12 were ineligible for vaccination during most of the study, as EUA for pediatric vaccination was not issued until partway through enrollment [59]. These younger enrollees and their parents (ages 30–50) experienced the highest attack rates (Table 3). These two groups are inextricably linked by close caregiving contact, frequent exposure to other unvaccinated individuals, and the high transmissibility of SARS-CoV-2. Our finding that young children were highly susceptible household contacts, and plausibly conduits of infection to their parents, is consistent with recent evidence positioning children as important participants in household transmission chains [32,33,45]. This pattern carries direct implications for the timing and prioritization of pediatric vaccination in future respiratory pandemics. The heightened exposure among adults in caregiving roles may also reflect the disproportionate share of hands-on care for young children—often shouldered by women—that intensified while daycare centers and schools were closed during the early phases of the pandemic [60–62].

The within-study variant comparisons reveal an instructive, and at first counterintuitive, pattern: the Alpha variant produced the highest secondary attack rate (61.9%; 95% CI 39.3– 84.6), exceeding Delta (31.0%) and Omicron (43.8%) in this population (Table 3). Because Alpha circulated when few contacts had been vaccinated, while Delta and Omicron spread as vaccination coverage rose, the apparent ordering reflects the interplay between intrinsic transmissibility and the vaccination status of contacts rather than the intrinsic transmissibility of these lineages alone. This interpretation is consistent with the Dutch cohort, in which Omicron BA.2 produced lower household transmission than the wild-type virus in an otherwise identical predecessor study, a difference the authors attributed largely to the immunity of household members rather than to lower intrinsic transmissibility [12], and with US multistate comparisons of Delta- and Omicron-era household transmission [63]. Alongside this, our data show early signals of the broader evolutionary trajectory of SARS-CoV-2: across successive variants, serial intervals shortened (from 4.0 days for Alpha to 3.4 days for Delta and 2.7 days for Omicron; Table 3) and illness severity declined, even as the virus retained efficient household spread.

These within-study trends—observed in a single study carried out throughout multiple infection waves using consistent methods—mirror the later-recognized shift toward shorter incubation and milder, though still highly transmissible, infection, as documented in a meta-analysis of variant-specific incubation periods (Alpha 5.0 days, Delta 4.4 days, Omicron 3.4 days) [64], household serial-interval comparisons of Delta and Omicron [65], an updated meta-analysis of household attack rates by variant and vaccination status [66], and national cohort data showing substantially lower severity of Omicron than Delta [67]. We note, however, that serial intervals ascertained from symptom diaries could also shorten if care-seeking and testing occurred earlier in the course of illness during later study periods, so this trend should be interpreted with caution.

Asymptomatic infection was rare among secondary cases (4 of 104 with a severity classification, 3.8%), 3- to 10-fold lower than estimates from several high-profile reports [34,68–70]. Because index cases were enrolled on the basis of symptoms, they were excluded from this comparison; household contacts, by contrast, were swabbed on a fixed schedule regardless of symptoms, so the low asymptomatic fraction among secondary cases is not explained by symptom-based selection. Several features of the study may contribute: daily diaries that captured even a single mild symptom (classified here as mild illness), an adult-predominant cohort, and a study period that ended before the later Omicron sublineages. Estimates from studies relying on routine surveillance or less sensitive symptom ascertainment are therefore not directly comparable. Serial intervals varied less than attack rates across subgroups, although adults aged 20–29 had the longest interval between exposure and symptom onset and could serve as a source of pre-symptomatic transmission. Other clinically relevant trends, though not statistically significant, included shorter serial intervals with increasing comorbidity burden and BMI (Table 3; Supplementary Fig. 1).

This study has several limitations. The population was predominantly White and highly educated, which may limit generalizability; notably, although Michigan Medicine serves patients from across southeast Michigan, recruitment was clinic-based in Ann Arbor—roughly 45 minutes from Detroit, with no public transportation linking the two cities at the time—and only 4.6% of participants identified as Black or African American. Because social vulnerability is independently associated with household infection risk [34,35], our estimates may be conservative for more vulnerable populations. Specimen collection on days 0, 5, and 10 may have missed brief infections, and index cases were identified through clinic-based PCR testing, so households relying solely on at-home testing would not have been captured. Vaccination of index cases was largely confined to the third study period (64 of 69 contacts of vaccinated index cases), when Delta and Omicron circulated and vaccination coverage among contacts was higher. Within that period the SAR differed little by index vaccination status (43.8% vs 47.6%), and the adjusted association was imprecise when study period was added to the model (OR 0.30, 95% CI 0.08–1.20). The association between index vaccination and household transmission therefore cannot be separated from other changes over the study period and should not be read as an estimate of vaccine effectiveness against transmission. Without genomic confirmation of every transmission chain, a small number of concurrent household cases may represent community co-introductions rather than within-household transmission [53]. Because illness was ascertained from self-reported daily symptom diaries, symptom-based outcomes are less certain in infants and young children, who cannot report symptoms directly and whose infections may present only as nonspecific signs such as poor feeding, fussiness, or lethargy [71]; this may have led to under-ascertainment of mild pediatric illness. Finally, the asymptomatic fraction reported here applies to secondary cases only, because index cases were symptomatic by eligibility, and serial intervals derived from symptom diaries may be sensitive to changes in the timing of care-seeking and testing over the study period. Our symptomatic case definition may also be considered narrow, as it did not capture presentations such as fatigue, rhinorrhea, or nasal congestion, cold-like symptoms that were among the most commonly reported as later variants emerged [72,73], potentially leading to under-ascertainment of milder illness.

MHome provides a consistently collected account of household SARS-CoV-2 transmission across the pandemic’s most dynamic period: enrollment began before vaccines were available, when most of the population was still susceptible, and continued as immunity accumulated through vaccination and infection. Its coverage of the pre-vaccine-to-vaccine transition across multiple variants within a single study protocol—using consistent intensive sampling throughout—yields comparisons that cross-study meta-analyses cannot replicate. The findings reinforce that unvaccinated children and their caregivers bear a disproportionate burden of transmission, a relevant finding in an era of decreasing vaccination rates and continued changes to population dynamics of immunity. We found that severe disease was rare and limited to unvaccinated participants and that variants trended toward shorter serial intervals and milder illness during the study period while remaining highly transmissible. Two findings carry lessons for the early response to a future pandemic. With every household member tested on a fixed schedule and symptoms recorded daily, more than half of contacts became infected, and nearly all secondary cases with a severity classification were symptomatic. Early estimates that depend on care-seeking or routine surveillance may therefore understate household spread and count mild illness as asymptomatic. Case-ascertained household studies such as MHome offer a rapidly deployable blueprint for characterizing transmission in future respiratory pandemics or outbreaks and for informing the timing and targeting of vaccination programs as a population moves from widespread susceptibility toward immunity.

## CRediT authorship contribution statement

Johnny A. Uelmen: Formal analysis, Investigation, Visualization, Writing – original draft, Writing – review & editing. Emma L. Svenson: Writing – review & editing. Sarah Gibes: Writing – review & editing. Joshua G. Petrie: Resources, Writing – review & editing. Erin J. McSpadden: Data curation. Emily E. Bendall: Resources, Investigation. Arnold S. Monto: Conceptualization, Resources, Writing – review & editing. Adam S. Lauring: Conceptualization, Resources, Supervision, Writing – review & editing. Emily T. Martin: Conceptualization, Funding acquisition, Resources, Supervision, Writing – review & editing.

## Data availability

De-identified data and analysis code generated for this study are available for research purposes subject to review and regulatory approval, through request to the study principal investigators (A.L. and E.T.M.).

## Supporting information

STROBE checklist

## Acknowledgments

We thank all individuals and families who participated in this study, and our healthcare partners in the region that made this research possible. We also thank Kendra Goforth, Samantha Harrison, Dolapo R. Raji, and Amy Getz for their contributions to data collection and curation.

