## Supplemental Table 1 and Supplemental Figure 1 for "Case-ascertained household study of SARS-CoV-2 transmission across the pre-vaccine to vaccine era in Southeast Michigan, 2020–2022"


**Supplemental Table 1.** Households (n=43, corresponding with 60 exposed contacts) where at least 2 members tested positive with the same laboratory-sequenced SARS-CoV-2 variant (SAR = 100% for all households included in this table). For the purposes of this study, this indicates local transmission likely occurred.

| Household Index[1] | Variant and Lineage | | # Households with Local Transmission / Total Households (per variant[2]) | Serial Interval (Days, 95% CI) |
|---|---|---|---|---|
| 8 | Alpha | | 11/17 (64.7%) | 3.5 (0.2-6.8) |
| 3 | Delta | | 3/25 (12.0%) | 4.3 (1.5-7.2) |
| 2 | Omicron | | 2/8 (25.0%) | 6.0 (N/A) |
| Unknown | Lineage | B.1 | 1/4 (25.0%) | 5.0 (N/A) |
| Unknown | | B.1.1 | 1/1 (100%) | N/A |
| 1 | | B.1.1.5 | 1/1 (100%) | N/A |
| 11 | | B.1.2 | 12/26 (46.2%) | 2.4 (0.7-4.1) |
| 2 | | B.1.234 | 1/2 (50.0%) | N/A |
| 2 | | B.1.240 | 2/2 (100%) | 3.0 (N/A) |
| 3 | | B.1.427 | 3/3 (100%) | 5 (N/A |
| 1 | | B.1.429 | 1/1 (100%) | N/A |
| Unknown | | B.1.526 | 1/1 (100%) | 6.0 (N/A) |
| Unknown | | B.1.609 | 1/1 (100%) | N/A |
| 1 | | C.37.1 | 1/1 (100%) | 3.0 (N/A) |
| 1 | | P.1 | 1/1 (100%) | 4.0 (N/A) |
| 1 | | P.2 | 1/1 (100%) | N/A |
| | Total Other | | 27/45 (60.0%) | 3.6 (1.6-5.5) |
| Total | | | 43/95 (45.3%) | 4.2 (3.0-5.3) |

### SUPPLEMENTAL FIGURE CAPTIONS

**Supplemental Figure 1**. Kaplan-Meier curves of the serial interval (days from the household index case’s illness onset to the contact’s illness onset) for the 112 secondary cases with a recorded onset date: all secondary cases (A), and by COVID-19 variant (B), vaccination status at the contact’s illness onset (C, infection after full vaccination vs. not fully vaccinated; D, fully vaccinated and boosted, fully vaccinated but not boosted, partially vaccinated, or not vaccinated), symptom severity (E; severity not recorded for 9 cases), and age group (F). Fully vaccinated: at least 14 days after the final primary-series dose; boosted: at least 14 days after an additional dose; partially vaccinated: at least one dose before onset without completing the series. Mean serial interval, days (SE): all secondary cases 2.76 (0.31); Alpha 2.23 (0.64), Delta 2.14 (0.86), Omicron 2.33 (1.14), other or unsequenced 3.03 (0.39); infection after full vaccination 2.92 (0.61), not fully vaccinated 2.71 (0.36); fully vaccinated and boosted 2.38 (1.29), fully vaccinated but not boosted 3.17 (0.69), partially vaccinated 0.80 (0.58), not vaccinated 2.83 (0.37); asymptomatic 2.67 (1.45), mild 2.85 (0.39), moderate 2.67 (0.67), severe (hospital admission) 1.50 (1.50); young child (0–4 years) 4.00 (1.70), older child (5–11 years) 3.50 (1.04), adolescent (12–17 years) 3.45 (1.08), adult ($\geq 18$ years) 2.38 (0.32). Log-rank tests: B, $\chi^2 = 1.50$, $df = 3$, $P = 0.68$ (Wilcoxon $\chi^2 = 2.00$, $P = 0.57$); C, $\chi^2 = 0.08$, $df = 1$, $P = 0.77$ (Wilcoxon $\chi^2 = 0.24$, $P = 0.63$); D, $\chi^2 = 3.77$, $df = 3$, $P = 0.29$ (Wilcoxon $\chi^2 = 3.81$, $P = 0.28$); E, $\chi^2 = 0.43$, $df = 3$, $P = 0.93$ (Wilcoxon $\chi^2 = 0.32$, $P = 0.96$); F, $\chi^2 = 3.74$, $df = 3$, $P = 0.29$ (Wilcoxon $\chi^2 = 2.24$, $P = 0.52$).

### Supplemental Figure 1.

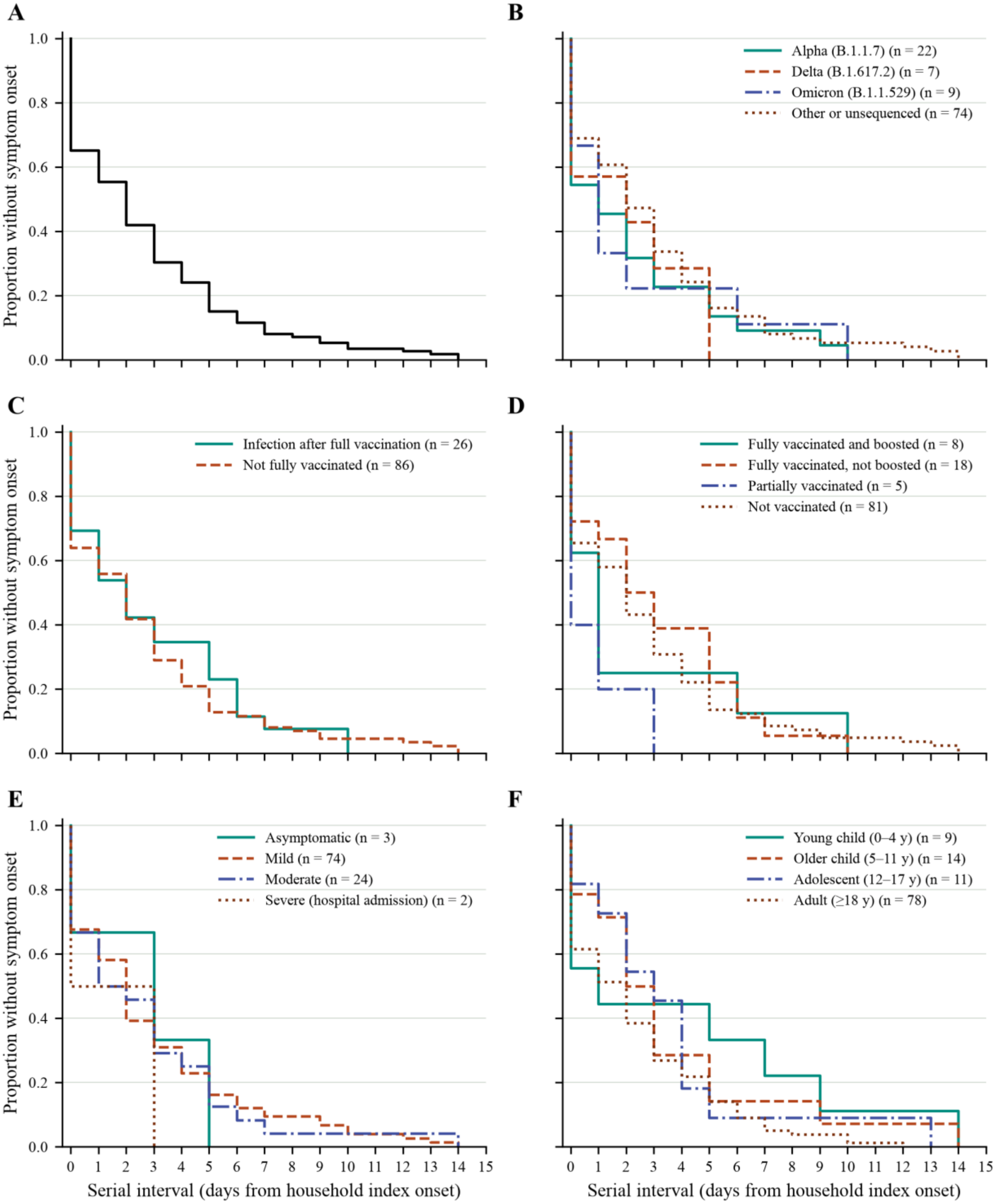
