## Supplementary material for "Case-ascertained household study of SARS-CoV-2 transmission across the pre-vaccine to vaccine era in Southeast Michigan, 2020–2022": STROBE checklist

### STROBE Statement: checklist of items that should be included in reports of cohort studies

Page numbers refer to the preprint manuscript file (30 pages). "Supplement" refers to the separate supplemental file.

| Section | Item | Recommendation | Where reported |
| --- | --- | --- | --- |
| Title and abstract | 1a | Indicate the study’s design with a commonly used term in the title or the abstract | Title and Abstract ("case-ascertained household study"), p. 1 |
| | 1b | Provide in the abstract an informative and balanced summary of what was done and what was found | Abstract, pp. 1–2 |
| Background/rationale | 2 | Explain the scientific background and rationale for the investigation being reported | Introduction, paragraphs 1–4, pp. 2–3 |
| Objectives | 3 | State specific objectives, including any prespecified hypotheses | Introduction, final paragraph, p. 3; primary outcomes in Methods 2.5, p. 6. No prespecified hypothesis is stated. |
| Study design | 4 | Present key elements of study design early in the paper | Introduction, final paragraph, p. 3; Methods 2.2, pp. 4–5 |
| Setting | 5 | Describe the setting, locations, and relevant dates, including periods of recruitment, exposure, follow-up, and data collection | Methods 2.2–2.3, pp. 4–5; study periods in Methods 2.6, p. 6; enrollment dates in Results 3.1, p. 7 |
| Participants | 6a | Give the eligibility criteria, and the sources and methods of selection of participants. Describe methods of follow-up | Methods 2.2, pp. 4–5; exclusions in Methods 2.5, p. 6 |
| | 6b | For matched studies, give matching criteria and number of exposed and unexposed | Not applicable (not a matched study) |
| Variables | 7 | Clearly define all outcomes, exposures, predictors, potential confounders, and effect modifiers. Give diagnostic criteria, if applicable | Methods 2.5, p. 6 (outcomes, index case and secondary case, severity, vaccination status); case definition in Methods 2.2, p. 4; model covariates in Methods 2.6, pp. 6–7, and Table 7, p. 27 |
| Data sources/measurement | 8 | For each variable of interest, give sources of data and details of methods of assessment (measurement). Describe comparability of assessment methods if there is more than one group | Methods 2.2–2.4, pp. 4–5; Methods 2.5, p. 6. Index cases and contacts followed the same swab and diary schedule. |
| Bias | 9 | Describe any efforts to address potential sources of bias | Methods 2.5, p. 6 (scheduled swabs regardless of |

| | | | |
|---|---|---|---|
| | | | symptoms; asymptomatic comparisons restricted to secondary cases; one date-based vaccination rule); Methods 2.6, pp. 6–7 (study period added to the model); Discussion, limitations, pp. 12–13 |
| Study size | 10 | Explain how the study size was arrived at | Results 3.1, p. 7, and Figure 1, p. 29 (all eligible households enrolled during the study period). No sample-size calculation is reported. |
| Quantitative variables | 11 | Explain how quantitative variables were handled in the analyses. If applicable, describe which groupings were chosen and why | Methods 2.5–2.6, pp. 6–7 (severity and vaccination categories; three study periods and how they were set); age, household-size and BMI groups in Tables 1 and 3, pp. 20, 22–23 |
| Statistical methods | 12a | Describe all statistical methods, including those used to control for confounding | Methods 2.6, pp. 6–7 |
| | 12b | Describe any methods used to examine subgroups and interactions | Methods 2.6, pp. 6–7 (subgroup means; index–contact vaccination groups; trend test). No interaction terms were tested. |
| | 12c | Explain how missing data were addressed | Methods 2.6, p. 6 (model restricted to contacts with complete covariate data, n = 204); Methods 2.5, p. 6 (severity classified for 243 of 266 cases); Table 7 footnote, p. 27; Figure 2 caption, p. 28. No imputation. |
| | 12d | If applicable, explain how loss to follow-up was addressed | Methods 2.5, p. 6 (eight households lost to follow-up were excluded); Figure 1, p. 29 |
| | 12e | Describe any sensitivity analyses | Methods 2.6, pp. 6–7 (study period added to the logistic model) |
| Participants | 13a | Report numbers of individuals at each stage of study—e.g., numbers potentially eligible, examined for eligibility, confirmed eligible, included in the study, completing follow-up, and analyzed | Results 3.1, p. 7; Methods 2.5, p. 6; Figure 1, p. 29 (enrolled, excluded and analyzed). Numbers screened or approached before enrollment are not reported. |
| | 13b | Give reasons for non-participation at each stage | Methods 2.5, p. 6; Results 3.1, p. 7; Figure 1, p. 29 (reasons for exclusion after enrollment) |
| | 13c | Consider use of a flow diagram | Figure 1, p. 29 |
| Descriptive data | 14a | Give characteristics of study participants (e.g., demographic, clinical, social) and information on exposures and potential confounders | Results 3.1, p. 7; Table 1, p. 20; Table 2, p. 21 |
| | 14b | Indicate number of participants with missing data for each | Table 1, p. 20, and Table 3, pp. 22–23 ("not provided or |

| | | | |
|---|---|---|---|
| | | variable of interest | refused" rows); Results 3.2, p. 8 (severity); Table 7 footnote, p. 27 |
| | 14c | Summarize follow-up time (e.g., average and total amount) | Follow-up schedule in Methods 2.2, pp. 4–5 (swabs on days 0, 5 and 10; 14 days of diaries; weekly contact for four weeks). Average and total follow-up time are not reported. |
| Outcome data | 15 | Report numbers of outcome events or summary measures over time | Results 3.2–3.4, pp. 8–9; Tables 2–5, pp. 21–25; Figure 2, p. 30 |
| Main results | 16a | Give unadjusted estimates and, if applicable, confounder-adjusted estimates and their precision (e.g., 95% confidence interval). Make clear which confounders were adjusted for and why they were included | Unadjusted: Results 3.3–3.4, pp. 8–9; Tables 3, 5 and 6, pp. 22–26. Adjusted: Results 3.5, p. 9; Table 7, p. 27 (covariates listed) |
| | 16b | Report category boundaries when continuous variables were categorized | Age groups in Tables 1, 3 and 4; study-period dates in Methods 2.6, p. 6, and Table 5, p. 25. BMI category cut-offs are not stated. |
| | 16c | If relevant, consider translating estimates of relative risk into absolute risk for a meaningful time period | Attack rates (absolute risks) are reported beside every odds ratio: Results 3.4–3.5, pp. 8–9; Table 6, p. 26 |
| Other analyses | 17 | Report other analyses done—e.g., analyses of subgroups and interactions, and sensitivity analyses | Results 3.3–3.5, pp. 8–9 (subgroups; index–contact vaccination groups; within-period comparison; study period added to the model); Supplement (Supplemental Table 1, Supplemental Figure 1) |
| Key results | 18 | Summarize key results with reference to study objectives | Discussion, paragraphs 1–2, p. 10 |
| Limitations | 19 | Discuss limitations of the study, taking into account sources of potential bias or imprecision. Discuss both direction and magnitude of any potential bias | Discussion, limitations paragraph, pp. 12–13 |
| Interpretation | 20 | Give a cautious overall interpretation of results considering objectives, limitations, multiplicity of analyses, results from similar studies, and other relevant evidence | Discussion, paragraphs 2–5, pp. 10–12, and final paragraph, pp. 13–14 |
| Generalizability | 21 | Discuss the generalizability (external validity) of the study results | Discussion, limitations paragraph, p. 12 |
| Funding | 22 | Give the source of funding and the role of the funders for the present study and, if applicable, for the original study on which the present article is based | Funding, p. 14 |

Checklist items are from the STROBE Statement (von Elm E, et al. Lancet 2007;370:1453–1457), available at https://www.strobe-statement.org under a Creative Commons Attribution license.
